# Trends in Adolescent Mental Health and Well-being: A 20-Year Repeated Cross-Sectional Study Using HBSC Data in Hamburg, Germany

**DOI:** 10.64898/2026.12.23.26371339

**Authors:** Anne Kaman, Julia Ploner, Ulrike Ravens-Sieberer, Lika Palabiyik, Anne Caroline Krefis, Franziska Reiss

## Abstract

**Background:** Evidence suggests deteriorating adolescent mental health over recent decades, yet trends vary across indicators and long-term regional data from Germany are scarce. We examined current prevalences and 20-year trends of psychological complaints, low life satisfaction and loneliness among adolescents in Hamburg, and their associations with sociodemographic and psychosocial factors.

**Methods:** Repeated cross-sectional data from four Health Behaviour in School-aged Children (HBSC) surveys in Hamburg (2005/06, 2009/10, 2013/14 and 2025/26; N = 5,607) among 11-, 13- and 15-year-olds were analysed. Trends were examined descriptively and using multilevel linear and logistic regression models.

**Results:** In 2025/26 (n = 1,949), the mean psychological complaints score was 2.23 (SD = 0.92; range 1–5), 8.8% reported low life satisfaction and 21.1% loneliness; girls, gender-diverse and older adolescents reported poorer mental well-being. Compared with 2005/06, psychological complaints were higher in 2025/26 (B = 0.307, 95% CI 0.211 to 0.403), whereas the odds of low life satisfaction were lower (OR = 0.452, 95% CI 0.325 to 0.630); loneliness did not differ (OR = 1.104, 95% CI 0.849 to 1.435). Higher schoolwork pressure was associated with poorer mental health, whereas easy communication with parents and greater classmate support were linked to better outcomes.

**Conclusion:** The divergent trends show that adolescent mental health cannot be described by a single trajectory. Gender-diverse adolescents, girls and older adolescents require particular attention, and the associations with schoolwork pressure, parent communication and classmate support point to school and family environments as targets for prevention.

**KEY MESSAGES:**

- **What is already known on this topic:** Large cross-national studies indicate increasing psychological complaints and loneliness among adolescents, but trends differ between countries and indicators. Region-specific data from Germany covering several indicators over a long time period are scarce.
- **What this study adds:** It shows that one in five adolescents in Hamburg reports loneliness, with particularly high rates among the small group of gender-diverse adolescents, and that the indicators follow different trajectories, with rising psychological complaints, declining low life satisfaction and stable loneliness. Schoolwork pressure, parent communication and classmate support were consistently associated with all three indicators.
- **How this study might affect research, practice or policy:** Monitoring of adolescent mental health should focus on different mental health indicators and prevention should address modifiable school and family conditions, with particular attention to gender-diverse adolescents, girls and older individuals.

## INTRODUCTION

Adolescence is a period of major change that lays the foundation for health and well-being later in life [1]. In recent years, the conditions in which young people grow up have changed, with increased social media use, economic instability, armed conflicts and climate-related concerns, and these developments are thought to affect adolescents’ mental health [2]. Mental health encompasses both negative dimensions, such as psychological distress or loneliness, and positive dimensions, such as high life satisfaction [3].

International research has shown a downward trend in adolescent mental well-being over recent decades, although trends differ depending on the indicator investigated [4]. Research from Germany indicates that psychosomatic complaints have increased from 2009/10 to 2022, while the prevalence of low life satisfaction fluctuated and increased between 2017/18 and 2022 [5]. Similarly, psychosomatic complaints increased in the Nordic countries over the past two decades [6] and loneliness rose across 38 countries from 2012 to 2022 [7]. To our knowledge, no study from Germany has examined trends in psychological complaints, life satisfaction and loneliness jointly over two decades and into the years following the COVID-19 pandemic while taking further associated psychosocial factors into account.

These trends may not affect all adolescents equally. Girls consistently report more emotional problems, lower life satisfaction and more loneliness than boys [8-10], and gender-diverse adolescents report considerably poorer mental health than their cisgender peers [11]. Older adolescents are lonelier than younger individuals [12], and mental health difficulties increase between ages 11 and 14 [8]. Adolescents from socioeconomically disadvantaged backgrounds generally show higher levels of mental health problems, lower life satisfaction and greater loneliness [12-14]. Current data on these differences and on whether they have changed over time are needed to identify groups that may require particular attention in prevention.

Psychosocial resources and demands in the family and school context are also closely linked to adolescents’ mental well-being. Support from family, teachers, classmates and friends is positively associated with life satisfaction [15, 16] and easy communication with parents and classmate support have been associated with lower loneliness and better mental well-being, internationally and in Germany [17-21]. In contrast, higher schoolwork pressure has been associated with lower life satisfaction [22], more psychosomatic complaints [23] and higher levels of loneliness [24]. Across 36 countries, increases in schoolwork pressure have partly accounted for the rise in psychosomatic complaints between 2002 and 2018 [25]. Yet few studies have examined such psychosocial factors alongside long-term trends in several mental health indicators, although they represent modifiable targets for prevention.

While national and international data are important to identify general trends, regional data can reveal patterns that may be masked in aggregated analyses and can guide context-specific prevention. Hamburg, Germany’s second largest city, offers a suitable setting. Its socially and ethnically diverse population and the social inequalities between its neighbourhoods make it relevant to examine differences in adolescent mental health by sociodemographic characteristics; representative surveys have been conducted there since 2005/06, allowing trends to be examined over two decades, and the findings directly inform the city’s prevention planning. We examined (1) current levels of psychological complaints, low life satisfaction and loneliness and their differences by gender identity, age and family affluence, (2) changes between 2005/06 and 2025/26 and whether these differed by sex, age and family affluence, and (3) associations of schoolwork pressure, communication with parents and classmate support with all three outcomes.

## METHODS

### Study design and sample

The HBSC study is a WHO collaborative cross-national survey conducted every four years in about 50 countries; Hamburg has participated since 2005/06 [26]. It targets 11-, 13- and 15-year-olds, mainly in grades 5, 7 and 9. Following the international HBSC protocol, general education schools in Hamburg were selected by two-stage random cluster sampling. Students completed self-report questionnaires in class using paper and pencil, except in 2017/18 and 2021/22, when schools could choose to participate online; these two waves (n = 144 and n = 100) were excluded, as no Hamburg-representative samples were drawn and Hamburg was represented only by schools of the national sample. The analytical sample comprised N = 5,607 adolescents: 2005/06 (n = 906, response rate 73.2%, March–June 2006), 2009/10 (n = 1,717, 75.0%, February–May 2010), 2013/14 (n = 1,035, 69.0%, February–July 2014) and 2025/26 (n = 1,949, 57.1%, December 2025–June 2026). Non-participation was mainly due to absence or missing parental consent.

As in previous cycles, ethics approval for 2025/26 was granted by the Local Psychological Ethics Committee at the Center for Psychosocial Medicine, UKE (LPEK-0931). The study followed the Declaration of Helsinki. Participation was voluntary and anonymous in all waves and required active informed consent from parents; in 2025/26, students in grades 7 and 9 additionally provided written informed consent.

### Measures

All variables were assessed and operationalised identically across the four survey waves.

#### Psychological complaints

Psychological complaints were assessed using the four psychological items of the validated HBSC Symptom Checklist (feeling low, irritability or bad temper, feeling nervous, difficulties in getting to sleep) [27]. Participants were asked how often they had experienced these symptoms during the past six months (“about every day” to “rarely or never”). Items were reverse coded and averaged, with higher scores reflecting more frequent complaints (Cronbach’s α = .75).

#### Life satisfaction

Life satisfaction was measured using the Cantril ladder [28], which has been validated in adolescents [29]. Adolescents indicated where they currently stood on a ladder ranging from 0 (“worst possible life”) to 10 (“best possible life”). In line with HBSC guidelines, scores of 0–5 were classified as low life satisfaction (= 1) and scores of 6–10 as high life satisfaction (= 0).

#### Loneliness

Loneliness was measured using the single item “Thinking about the last week, have you felt lonely?” from the KIDSCREEN-10 questionnaire [30]. Response options were “never”, “seldom”, “quite often”, “very often” and “always”. The item was dichotomised into lonely (“quite often”, “very often”, “always” = 1) versus not lonely (“never”, “seldom” = 0).

#### Sociodemographic characteristics

Students were categorised into 11-, 13- and 15-year age groups (±12 months around 11.5, 13.5 and 15.5 years) based on their reported month and year of birth. Sex was recorded as boy or girl in all survey waves; in 2025/26, sex and gender identity were assessed separately. Gender identity (boys, girls, gender-diverse) was used for the 2025/26 analyses, whereas trend analyses were based on sex. Family affluence was assessed with the four Family Affluence Scale (FAS) items available in all waves (car ownership, own bedroom, number of computers, family holidays) [31]. Following HBSC guidelines, relative affluence was calculated within each wave, stratified by age and sex, and categorised as low (lowest 20%), medium (middle 60%) and high (highest 20%).

#### Schoolwork pressure

Perceived schoolwork pressure was assessed using the single item “How pressured do you feel by the schoolwork you have to do?” Response categories ranged from “not at all” (1) to “a lot” (4). Responses were dichotomised into low (“not at all” and “a little” = 0) and high (“some” and “a lot” = 1) schoolwork pressure, following HBSC guidelines.

#### Classmate support

Classmate support was assessed with the HBSC classmate support subscale (“The students in my class(es) enjoy being together”, “Most of the students in my class(es) are kind and helpful”, “Other students accept me as I am”). Response options ranged from 1 = strongly agree to 5 = strongly disagree. Items were reverse coded and averaged, with higher values representing stronger support (range 1–5; Cronbach’s α = .71).

#### Communication with parents and stepparents

Communication with parents or stepparents was assessed using four items asking how easy it was to talk to one’s mother, father, stepmother or stepfather about things that were really bothering them. Responses were dichotomised into easy communication with at least one parental figure (“very easy” or “easy” = 1) versus difficult communication (“difficult” or “very difficult” = 0). The response option “don’t have or see this person” was treated as missing, following HBSC guidelines.

### Statistical analysis

All analyses were conducted in R (version 4.6.1) using the packages survey, lme4, emmeans, effectsize, mice, miceadds, mitml and lavaan. To address the first research question, weighted prevalence rates and means for 2025/26 were estimated in total and by gender identity, age group and family affluence. Subgroup differences were tested using Rao–Scott-corrected χ^2^ tests (low life satisfaction, loneliness) and design-based Wald tests (psychological complaints), accounting for weighting and clustering within schools and classes, with Cramér’s V and η^2^ as effect sizes; if the global test was significant, Bonferroni-adjusted pairwise comparisons followed.

To address the second research question, trends were first described in total and by sex, age group and family affluence, including mean life satisfaction (0–10) to examine whether changes in low life satisfaction reflected a change in the overall distribution. As weights were not available for all survey waves, trend analyses were based on unweighted data. Changes over time were then tested using three-level regression models with random intercepts for schools and for classes within schools; intraclass correlation coefficients (ICCs) were derived from unconditional models. Psychological complaints were analysed using linear models (unstandardised B) and low life satisfaction and loneliness using logistic models (ORs), estimated by maximum likelihood. Model 1 included survey wave (reference: 2005/06), age group, sex and family affluence; interactions of survey wave with sex, age group and family affluence were added in separate models and tested using likelihood-ratio tests. Model 2 additionally included schoolwork pressure, communication with parents and stepparents, and classmate support to examine their associations with the outcomes and whether differences between survey waves changed. All coefficients represent mutually adjusted associations, not causal effects. Estimates with 95% CIs excluding 0 (B) or 1 (OR) were considered significant.

Three sensitivity analyses were conducted. First, Model 2 was re-estimated after multilevel multiple imputation (20 data sets) of missing values in outcomes and predictors among adolescents with a valid age group. Second, as the proportion of academic-track students varied between survey waves (Supplementary Table 1), Models 1 and 2 were additionally adjusted for school type (Gymnasium vs other). Third, to ensure that mean scores of psychological complaints were comparable across waves, measurement invariance was tested using multiple-group confirmatory factor analysis; invariance was considered supported if the CFI decreased by ≤ 0.010 and the RMSEA increased by ≤ 0.015 compared with the preceding model [32].

## RESULTS

Analyses were complete-case analyses (Model 1: n = 5,048–5,056; Model 2: n = 4,729–4,734; Supplementary Figure 1). Compared with included adolescents, those excluded from Model 2 were more often 11 years old (56.1% vs 33.2%) and from low-affluence families (29.9% vs 19.3%), and more often reported low life satisfaction (15.9% vs 12.4%).

The 2025/26 sample comprised 1,949 participants (mean age 13.16 years, SD = 1.66), with a balanced gender distribution (46.7% girls, 51.3% boys, 1.9% gender-diverse adolescents) and predominantly medium family affluence (62.8%). Overall, 8.8% reported low life satisfaction and 21.1% loneliness, while the mean psychological complaints score was 2.23 (SD = 0.92, range 1–5). One in three respondents (33.2%) reported high schoolwork pressure, 85.5% reported easy communication with at least one parent or stepparent, and mean classmate support was 3.88 (SD = 0.79, range 1–5) (Table 1).

**Table 1.** Descriptive statistics of the analytical sample in 2025/26 (n = 1,949)

| Variable | Range | *M* (*SD*) or % |
|---|---|---|
| Psychological complaints, *M* (*SD*) | 1–5 | 2.23 (0.92) |
| Life satisfaction, % |  |  |
| Low |  | 8.8 |
| High |  | 91.2 |
| Loneliness, % |  |  |
| Low |  | 78.9 |
| High |  | 21.1 |
| Age (years), *M* (*SD*) | 9.7–18.8 | 13.16 (1.66) |
| Age group, % |  |  |
| 11 years-old |  | 35.0 |
| 13 years-old |  | 35.1 |
| 15 years-old |  | 30.0 |
| Gender identity, % |  |  |
| Boys |  | 51.3 |
| Girls |  | 46.7 |
| Gender-diverse |  | 1.9 |
| Family affluence, % |  |  |
| Low |  | 21.6 |
| Medium |  | 62.8 |
| High |  | 15.6 |
| Schoolwork pressure, % |  |  |
| Low |  | 66.8 |
| High |  | 33.2 |
| Communication with parents or stepparents, % |  |  |
| Easy/very easy |  | 85.5 |
| Difficult/very difficult |  | 14.5 |
| Classmate support, *M* (*SD*) | 1–5 | 3.88 (0.79) |

*Note.* Weighted percentages, means, and standard deviations. Range = observed range; *M* = mean; *SD* = standard deviation.

Mental well-being differed across sociodemographic groups in 2025/26 (Table 2). Compared with boys, girls and gender-diverse adolescents reported more psychological complaints and higher prevalence rates of low life satisfaction and loneliness, with the highest levels among gender-diverse adolescents. In this group, 47.8% reported low life satisfaction (n = 34; 95% CI 29.3 to 66.9), 75.9% reported loneliness (n = 31; 95% CI 58.5 to 87.5), and the mean psychological complaints score was 3.29 (n = 35; 95% CI 2.83 to 3.74).

**Table 2.**
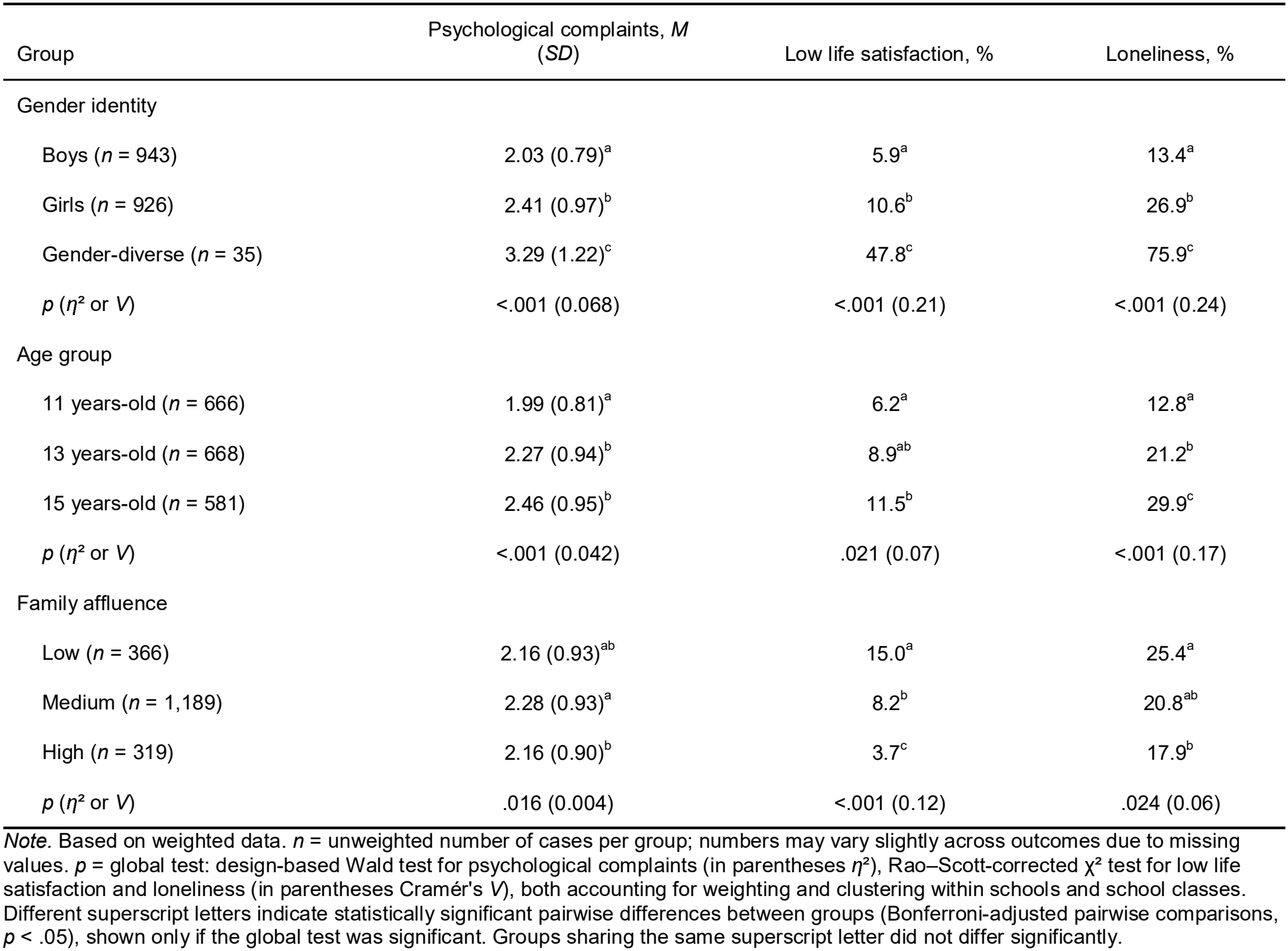
Subgroup differences in mental well-being by gender identity, age group, and family affluence in 2025/26.

Psychological complaints were higher among 13- and 15-year-olds than among 11-year-olds, and loneliness was higher in each older age group. Low life satisfaction was more common among 15-year-olds than among 11-year-olds and differed between all three family affluence groups. Differences by family affluence were small for psychological complaints (η^2^ = .004), with slightly higher scores in the medium than in the high affluence group, and loneliness was more common among adolescents with low than with high affluence.

As trend analyses were based on unweighted data, values for 2025/26 differ slightly from the weighted estimates reported above. Descriptively, psychological complaints were higher in 2025/26 than in earlier waves in all subgroups, with the largest increase among 15-year-olds and the smallest among adolescents with low family affluence. Low life satisfaction was less common in 2025/26 in all subgroups, while girls, 15-year-olds and adolescents with low family affluence had the highest rates in each wave. Accordingly, mean life satisfaction increased from 7.43 to 8.05. Loneliness remained stable overall, but increased among girls and 15-year-olds up to 2013/14 and remained at that level, whereas it decreased slightly among boys and 11-year-olds. Among adolescents with low family affluence, loneliness was more prevalent in 2025/26 than in 2005/06, whereas in the medium and high affluence groups it fluctuated but was similar in both years (Supplementary Tables 1 and 2, Figure 1).

**Figure 1.**
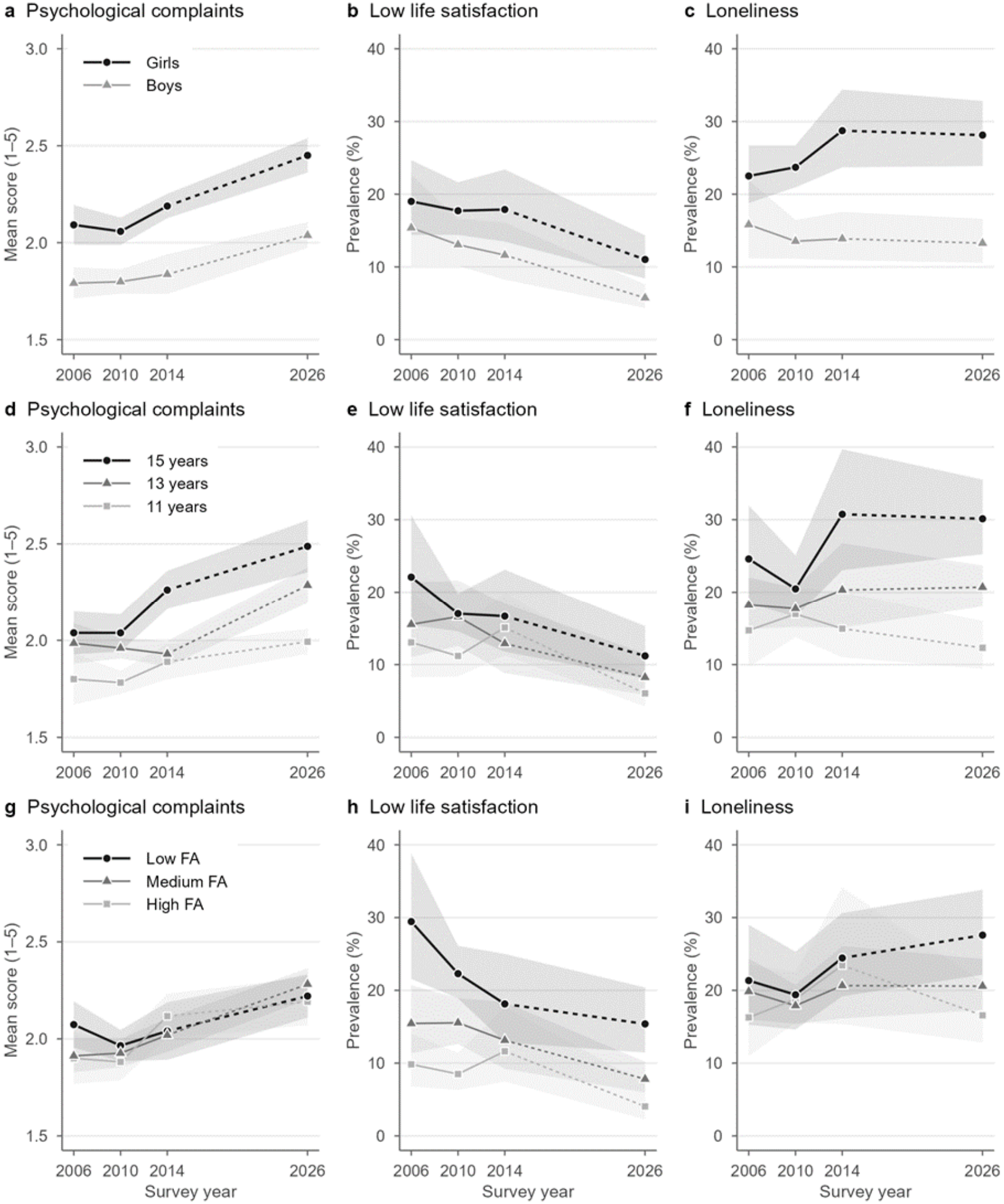
Psychological complaints, low life satisfaction and loneliness among adolescents in Hamburg by sex (a–c), age group (d–f) and family affluence (g–i), 2006 to 2026. Note. Survey years: 2006 = 2005/06, 2010 = 2009/10, 2014 = 2013/14, 2026 = 2025/26. Dashed lines indicate the 12-year interval between 2014 and 2026, for which no Hamburg-representative data were available. Trend analyses were based on unweighted data. Shaded areas represent 95% confidence intervals accounting for clustering within schools; FA = family affluence.

Likelihood-ratio tests indicated that trends in psychological complaints (p = .035) and loneliness (p = .046) differed by age group, but not by sex or family affluence, whereas trends in low life satisfaction did not differ by sex, age group or family affluence. For psychological complaints, the increase between 2005/06 and 2025/26 was larger among 15-year-olds than among 11-year-olds, whereas for loneliness no individual interaction term was significant (Supplementary Table 3).

The null models showed clustering at the school and class level for all three outcomes (ICCs: .082 for psychological complaints, .099 for low life satisfaction and .056 for loneliness). Compared with both 2005/06 and 2013/14, psychological complaints were higher and the odds of low life satisfaction lower in 2025/26, whereas loneliness did not differ across survey waves (Table 3). Older adolescents reported more psychological complaints and had higher odds of loneliness and, particularly at age 15, of low life satisfaction. Girls reported more psychological complaints and had higher odds of low life satisfaction and loneliness than boys. Medium and high family affluence were associated with lower odds of low life satisfaction and, for loneliness, with lower odds in both the medium and high affluence groups, although the confidence interval included 1 for high affluence. Family affluence was not associated with psychological complaints.

**Table 3.** Multilevel regression analyses of changes in mental well-being between 2005/06 and 2025/26 (Model 1)

| Predictor | Psychological complaints<br>*B* (95% CI) | Low life satisfaction<br>OR (95% CI) | Loneliness<br>OR (95% CI) |
|---|---|---|---|
| Survey wave |  |  |  |
| 2005/06 (Ref.) |  |  |  |
| 2009/10 | −0.015 (−0.114 to 0.084) | 0.920 (0.668 to 1.267) | 0.968 (0.738 to 1.269) |
| 2013/14 | 0.072 (−0.039 to 0.183) | 0.792 (0.548 to 1.143) | 1.170 (0.864 to 1.584) |
| 2025/26 | 0.307 (0.211 to 0.403) | 0.452 (0.325 to 0.630) | 1.104 (0.849 to 1.435) |
| Post-hoc contrast |  |  |  |
| 2025/26 (Ref. 2013/14) | 0.235 (0.139 to 0.331) | 0.571 (0.403 to 0.809) | 0.944 (0.723 to 1.232) |
| Age |  |  |  |
| 11 years (Ref.) |  |  |  |
| 13 years | 0.187 (0.122 to 0.251) | 1.250 (1.000 to 1.563) | 1.375 (1.142 to 1.656) |
| 15 years | 0.338 (0.268 to 0.407) | 1.673 (1.328 to 2.107) | 2.103 (1.743 to 2.539) |
| Sex |  |  |  |
| Boys (Ref.) |  |  |  |
| Girls | 0.343 (0.296 to 0.390) | 1.714 (1.440 to 2.042) | 2.316 (2.000 to 2.683) |
| Family affluence |  |  |  |
| Low (Ref.) |  |  |  |
| Medium | −0.040 (−0.102 to 0.021) | 0.561 (0.459 to 0.686) | 0.818 (0.681 to 0.982) |
| High | −0.047 (−0.124 to 0.030) | 0.352 (0.261 to 0.475) | 0.816 (0.645 to 1.033) |
| *n* | 5,056 | 5,050 | 5,048 |

*Note.* Multilevel linear (psychological complaints) and binary logistic regression models (low life satisfaction, loneliness) with random intercepts for schools and for school classes within schools; unweighted data; complete-case analyses. *B* = unstandardised regression coefficient; OR = odds ratio; CI = confidence interval. Post-hoc contrast: comparison of 2025/26 with 2013/14 based on estimated marginal means, averaged over the other predictors (*B* = difference in means; OR = odds ratio).

In Model 2, higher schoolwork pressure was associated with poorer outcomes, and easy communication with parents and greater classmate support with better outcomes on all three indicators (Table 4). After including these factors, the increase in psychological complaints between 2005/06 and 2025/26 was about half as large and the odds of low life satisfaction were further reduced. The odds of loneliness in 2025/26 did not differ from 2005/06 (OR = 0.790, 95% CI 0.591 to 1.056) but were lower than in 2013/14 (OR = 0.703, 95% CI 0.522 to 0.947). Age differences in low life satisfaction, the higher odds of loneliness among 13-year-olds and the association between family affluence and loneliness were no longer significant.

**Table 4.** Multilevel regression analyses of time trends in adolescent mental well-being and associations with schoolwork pressure and social resources (Model 2)

| Predictor | Psychological complaints<br>*B* (95% CI) | Low life satisfaction<br>OR (95% CI) | Loneliness<br>OR (95% CI) |
|---|---|---|---|
| Survey wave |  |  |  |
| 2005/06 (Ref.) |  |  |  |
| 2009/10 | −0.069 (−0.167 to 0.030) | 0.820 (0.600 to 1.120) | 0.844 (0.630 to 1.130) |
| 2013/14 | 0.044 (−0.067 to 0.155) | 0.768 (0.536 to 1.102) | 1.124 (0.808 to 1.562) |
| 2025/26 | 0.169 (0.071 to 0.266) | 0.283 (0.201 to 0.397) | 0.790 (0.591 to 1.056) |
| Post-hoc contrast |  |  |  |
| 2025/26 (Ref. 2013/14) | 0.125 (0.025 to 0.224) | 0.368 (0.258 to 0.524) | 0.703 (0.522 to 0.947) |
| Age |  |  |  |
| 11 years (Ref.) |  |  |  |
| 13 years | 0.125 (0.064 to 0.186) | 1.068 (0.844 to 1.352) | 1.144 (0.934 to 1.402) |
| 15 years | 0.196 (0.130 to 0.262) | 1.196 (0.934 to 1.530) | 1.533 (1.244 to 1.890) |
| Sex |  |  |  |
| Boys (Ref.) |  |  |  |
| Girls | 0.298 (0.252 to 0.343) | 1.670 (1.382 to 2.019) | 2.275 (1.940 to 2.667) |
| Family affluence |  |  |  |
| Low (Ref.) |  |  |  |
| Medium | 0.008 (−0.053 to 0.069) | 0.616 (0.497 to 0.765) | 0.910 (0.746 to 1.112) |
| High | 0.013 (−0.063 to 0.088) | 0.367 (0.267 to 0.505) | 0.984 (0.764 to 1.266) |
| Schoolwork pressure |  |  |  |
| Low (Ref.) |  |  |  |
| High | 0.257 (0.204 to 0.309) | 1.467 (1.200 to 1.794) | 1.379 (1.166 to 1.633) |
| Communication with parents |  |  |  |
| Difficult/very difficult (Ref.) |  |  |  |
| Very easy/easy | −0.566 (−0.636 to −0.495) | 0.357 (0.285 to 0.447) | 0.318 (0.261 to 0.387) |
| Classmate support | −0.253 (−0.287 to −0.220) | 0.512 (0.453 to 0.578) | 0.548 (0.491 to 0.611) |
| *n* | 4,734 | 4,734 | 4,729 |

*Note.* Multilevel linear (psychological complaints) and binary logistic regression models (low life satisfaction, loneliness) with random intercepts for schools and for school classes within schools; unweighted data; complete-case analyses. *B* = unstandardised regression coefficient; OR = odds ratio; CI = confidence interval. Post-hoc contrast: comparison of 2025/26 with 2013/14 based on estimated marginal means, averaged over the other predictors (*B* = difference in means; OR = odds ratio).

After multiple imputation, the results of Model 2 were similar, except that the higher odds of loneliness among 13-year-olds were significant (Supplementary Table 4). Additional adjustment for school type did not change the direction or significance of any association. Partial scalar invariance of the psychological complaints scale across survey waves was supported after freeing the intercept of ‘feeling low’ (scalar vs metric model, ΔCFI = −0.006, ΔRMSEA = 0.010).

## DISCUSSION

This study examined current levels and 20-year trends in psychological complaints, low life satisfaction and loneliness among adolescents in Hamburg. In 2025/26, girls, older adolescents and especially gender-diverse adolescents reported poorer mental well-being. Between 2005/06 and 2025/26, psychological complaints increased, low life satisfaction became less common and loneliness remained stable overall. Higher schoolwork pressure was associated with poorer outcomes, whereas easy communication with parents and classmate support were associated with better outcomes on all three indicators.

The sociodemographic differences are consistent with previous research [5, 10, 12, 13, 33]. Lower well-being among older adolescents may partly reflect increased schoolwork pressure with age [25] and pubertal challenges [1]. Possible explanations for poorer mental well-being among girls include gender norms and a stronger association between educational pressure and mental health problems among girls [9], while the particularly poor outcomes among gender-diverse adolescents may reflect minority stressors such as discrimination and social rejection [11]. Family affluence was associated with life satisfaction and, to a lesser extent, with loneliness, whereas differences in psychological complaints were very small or absent. Life satisfaction is a global evaluation of one’s life and may therefore be more closely linked to material affluence and social comparison, whereas psychological complaints may reflect everyday stressors that affect adolescents across socioeconomic groups.

The increase in psychological complaints is consistent with national and international trends [5, 25]. Low life satisfaction, in contrast, was less common in 2025/26, in line with the long-term decline in low life satisfaction in Germany between 2009/10 and 2022 [5] but not with international evidence, where life satisfaction showed no clear overall change but varied considerably between countries [25]. These divergent trends are consistent with dual-factor models, which assume that psychological distress and subjective well-being are separate dimensions that may develop independently over time [34]: adolescents may experience psychological symptoms more frequently while still evaluating their lives positively. In addition, reduced stigma and greater awareness of mental health may have increased the reporting of complaints. According to the prevalence inflation hypothesis, awareness efforts may not only help adolescents recognise previously unreported problems but may also lead them to interpret everyday stress as mental health symptoms [35].

Loneliness remained stable overall, in line with stable trends in England between 2006 and 2014 [12], whereas German cohort data suggest an increase before and during the pandemic [36] and cross-national studies have reported rising loneliness [7]. These differences may partly reflect the measures, age groups and designs used: the cross-national study assessed loneliness at school among 15- to 16-year-olds only [7], while our measure assessed loneliness in general and included 11- to 15-year-olds. Descriptively, loneliness among 15-year-olds in our sample was higher in 2025/26 than in 2005/06, increased among girls and decreased slightly among boys and 11-year-olds. As peer relationships become more important with age, loneliness can arise when these relationships are not perceived as satisfying [37] and girls may attach greater importance to close relationships, which may make them more vulnerable to unmet relational needs [10]. Changes in adolescents’ social environment, such as a switch towards online interaction [38] may therefore have affected older adolescents and girls more strongly.

Consistent with previous evidence, higher schoolwork pressure was associated with poorer outcomes [22, 23] and easy communication with parents [17, 18, 39] and classmate support [20, 21] with better outcomes. Descriptively, these conditions also changed over time: the proportion of adolescents reporting high schoolwork pressure increased across survey waves, whereas classmate support was lower in 2025/26 than in earlier waves. The rise in schoolwork pressure is in line with the assumption that increased pressure is related to increasing complaints over time [25], for example through chronic stress and reduced opportunities for recovery [40]. After adjustment for these factors, the differences between 2005/06 and 2025/26 were more favourable for all three outcomes and several sociodemographic differences were attenuated, suggesting that rising schoolwork pressure and declining classmate support may have contributed to the observed trends. However, adolescents with poorer mental health may also perceive schoolwork as more demanding and their relationships as less supportive. As the data are cross-sectional, the direction of these associations cannot be determined.

Strengths of this study include repeated HBSC surveys over two decades in the same urban context, population-based samples, standardised measures, the joint analysis of three indicators and multilevel models accounting for clustering. Several limitations should be considered. First, the repeated cross-sectional design does not allow conclusions about individual trajectories or causality. Second, as the largest changes occurred between 2013/14 and 2025/26, it remains unclear whether they reflect a long-term trend or a temporary consequence of the pandemic. Third, the response rate declined from 73% to 57% and the proportion of academic-track students varied between waves, although adjustment for school type did not change the findings. Fourth, all measures were self-reported, and loneliness and schoolwork pressure were assessed with single items. Fifth, excluded adolescents were younger and more often from low-affluence families, although results were similar with multiple imputation. Sixth, the findings may not be transferable to rural regions. Finally, findings for gender-diverse adolescents should be interpreted cautiously due to the small subgroup size.

To conclude, the diverging trends underline the need to monitor adolescent mental well-being using multiple indicators, with particular attention to older adolescents, girls and gender-diverse adolescents. Prevention should not focus only on individual skills but also address modifiable conditions in schools and families, for example by reducing excessive academic pressure, fostering supportive classroom environments and strengthening parent–adolescent communication. Continued monitoring will show whether the patterns observed in 2025/26 persist.

## Contributors

AK conceptualised the study, contributed to data collection, acquired funding and supervised the work. JP contributed to data collection, planned and conducted the statistical analyses, interpreted the results and drafted the manuscript. LP coordinated the study and contributed to data collection. UR-S conceptualised the study and supervised the work. ACK contributed to funding acquisition. FR conceptualised the study, contributed to data collection, acquired funding and supervised the work. All authors contributed to the interpretation of the findings, critically revised the manuscript and approved the final version. AK and JP contributed equally and share first authorship. FR is the guarantor and accepts full responsibility for the work and the conduct of the study.

## Data availability statement

The current HBSC data are not publicly available, as their use is reserved for the HBSC Study Group during the first three years following data collection. Use of the data by third parties is possible upon request.

## Acknowledgements

We would like to thank all students, schools, teachers, and school administrators who participated in and supported the HBSC surveys in Hamburg.

## AI use statement

During the preparation of this manuscript, the authors used ChatGPT (OpenAI) and Claude (Anthropic) for language editing and improvement of readability. The authors reviewed and edited all AI-assisted text and take full responsibility for the content of the manuscript.

