## Supplement for "Trends in Adolescent Mental Health and Well-being: A 20-Year Repeated Cross-Sectional Study Using HBSC Data in Hamburg, Germany"

Corresponding author: Dr Franziska Reiss, Department of Child and Adolescent Psychiatry, Psychotherapy, and Psychosomatics, University Medical Center Hamburg-Eppendorf, Martinistraße 52, 20246 Hamburg, Germany; f.reiss@uke.de

**Supplementary Table 1**

Sample Characteristics by Survey Wave (Main Analysis)

| Variable | 2005/06 | 2009/10 | 2013/14 | 2025/26 |
| --- | --- | --- | --- | --- |
| *n* | 906 | 1,717 | 1,035 | 1,949 |
| Psychological complaints, *M* (*SD*) | 1.94 (0.88) | 1.93 (0.87) | 2.02 (0.86) | 2.25 (0.92) |
| Life satisfaction (0–10), *M* (*SD*) | 7.43 (1.99) | 7.39 (1.93) | 7.45 (1.81) | 8.05 (1.69) |
| Life satisfaction, % |  |  |  |  |
| Low | 17.1 | 15.3 | 14.9 | 8.5 |
| High | 82.9 | 84.7 | 85.1 | 91.5 |
| Loneliness, % |  |  |  |  |
| Low | 80.9 | 81.5 | 78.3 | 79.1 |
| High | 19.1 | 18.5 | 21.7 | 20.9 |
| Age group, % |  |  |  |  |
| 11 years | 32.4 | 38.5 | 37.3 | 34.8 |
| 13 years | 38.4 | 38.4 | 31.2 | 34.9 |
| 15 years | 29.2 | 23.0 | 31.5 | 30.3 |
| Sex, % |  |  |  |  |
| Boys | 50.3 | 50.9 | 47.5 | 49.8 |
| Girls | 49.7 | 49.1 | 52.5 | 50.2 |
| Family affluence, % |  |  |  |  |
| Low | 19.2 | 20.9 | 19.9 | 19.4 |
| Medium | 60.6 | 57.1 | 60.8 | 63.4 |
| High | 20.2 | 22.1 | 19.3 | 17.3 |
| School type, % |  |  |  |  |
| Gymnasium | 42.6 | 53.0 | 71.8 | 52.7 |
| Other school types | 57.4 | 47.0 | 28.2 | 47.3 |
| Schoolwork pressure, % |  |  |  |  |
| Low | 78.8 | 75.7 | 73.2 | 66.7 |
| High | 21.2 | 24.3 | 26.8 | 33.3 |
| Communication with parents, % |  |  |  |  |
| Very easy/easy | 89.1 | 87.8 | 89.4 | 85.4 |
| Difficult/very difficult | 10.9 | 12.2 | 10.6 | 14.6 |
| Classmate support, *M* (*SD*) | 4.20 (0.74) | 4.10 (0.70) | 4.11 (0.61) | 3.90 (0.78) |

*Note.* Unweighted data; percentages refer to valid responses. Gymnasium (academic track) before and after the 2010 Hamburg school reform; other school types comprise all other secondary school types. *M* = mean; *SD* = standard deviation.

**Supplementary Table 2**

Psychological Complaints, Life Satisfaction and Loneliness by Survey Wave, Sex, Age Group and Family Affluence

| Group | 2005/06 | 2009/10 | 2013/14 | 2025/26 |
| --- | --- | --- | --- | --- |
| *n* |  |  |  |  |
| Total | 906 | 1,717 | 1,035 | 1,949 |
| Boys | 455 | 872 | 492 | 964 |
| Girls | 449 | 840 | 543 | 973 |
| 11 years | 278 | 644 | 383 | 666 |
| 13 years | 330 | 642 | 321 | 668 |
| 15 years | 251 | 385 | 324 | 581 |
| Low FA | 166 | 334 | 183 | 365 |
| Medium FA | 524 | 913 | 559 | 1,195 |
| High FA | 175 | 353 | 178 | 326 |
| Psychological complaints, *M* (95% CI) |  |  |  |  |
| Total | 1.94 (1.86 to 2.02) | 1.93 (1.88 to 1.97) | 2.02 (1.95 to 2.10) | 2.25 (2.17 to 2.32) |
| Boys | 1.79 (1.71 to 1.87) | 1.80 (1.74 to 1.86) | 1.84 (1.73 to 1.94) | 2.04 (1.97 to 2.10) |
| Girls | 2.09 (1.99 to 2.19) | 2.06 (1.99 to 2.13) | 2.19 (2.13 to 2.25) | 2.45 (2.36 to 2.54) |
| 11 years | 1.80 (1.67 to 1.93) | 1.78 (1.72 to 1.84) | 1.89 (1.80 to 1.98) | 1.99 (1.93 to 2.06) |
| 13 years | 1.99 (1.88 to 2.09) | 1.96 (1.91 to 2.01) | 1.93 (1.87 to 1.99) | 2.29 (2.19 to 2.38) |
| 15 years | 2.04 (1.93 to 2.15) | 2.04 (1.94 to 2.13) | 2.26 (2.16 to 2.36) | 2.49 (2.35 to 2.62) |
| Low FA | 2.07 (1.95 to 2.19) | 1.96 (1.89 to 2.04) | 2.04 (1.89 to 2.19) | 2.22 (2.11 to 2.33) |
| Medium FA | 1.91 (1.83 to 2.00) | 1.93 (1.85 to 2.00) | 2.02 (1.93 to 2.11) | 2.28 (2.20 to 2.36) |
| High FA | 1.90 (1.77 to 2.03) | 1.88 (1.79 to 1.98) | 2.12 (2.00 to 2.23) | 2.19 (2.07 to 2.31) |
| Low life satisfaction, % (95% CI) |  |  |  |  |
| Total | 17.1 (12.9 to 22.4) | 15.3 (12.7 to 18.3) | 14.9 (11.7 to 18.9) | 8.5 (6.7 to 10.6) |
| Boys | 15.4 (10.1 to 22.7) | 13.1 (10.1 to 16.7) | 11.6 (8.2 to 16.2) | 5.7 (4.3 to 7.5) |
| Girls | 19.0 (14.4 to 24.6) | 17.7 (14.4 to 21.6) | 17.9 (13.5 to 23.4) | 11.0 (8.4 to 14.3) |
| 11 years | 13.0 (8.2 to 20.1) | 11.2 (8.3 to 14.8) | 15.1 (11.3 to 19.9) | 6.0 (4.2 to 8.6) |
| 13 years | 15.5 (11.0 to 21.4) | 16.6 (12.6 to 21.6) | 12.9 (8.9 to 18.4) | 8.2 (5.8 to 11.5) |
| 15 years | 22.1 (15.4 to 30.6) | 17.0 (14.6 to 19.8) | 16.7 (11.8 to 23.1) | 11.2 (8.1 to 15.3) |
| Low FA | 29.4 (21.6 to 38.8) | 22.3 (18.9 to 26.1) | 18.1 (12.8 to 25.0) | 15.4 (11.4 to 20.4) |
| Medium FA | 15.4 (11.4 to 20.7) | 15.5 (12.7 to 18.9) | 13.1 (9.2 to 18.4) | 7.8 (6.0 to 10.1) |
| High FA | 9.8 (6.8 to 14.0) | 8.5 (6.3 to 11.4) | 11.6 (7.5 to 17.7) | 4.0 (2.2 to 7.2) |
| Loneliness, % (95% CI) |  |  |  |  |
| Total | 19.1 (15.4 to 23.4) | 18.5 (16.5 to 20.7) | 21.7 (17.8 to 26.2) | 20.9 (17.9 to 24.2) |
| Boys | 15.8 (11.2 to 21.9) | 13.5 (11.1 to 16.4) | 13.9 (10.9 to 17.5) | 13.3 (10.5 to 16.6) |
| Girls | 22.5 (18.8 to 26.7) | 23.7 (20.9 to 26.7) | 28.7 (23.7 to 34.4) | 28.1 (23.9 to 32.8) |
| 11 years | 14.7 (9.7 to 21.7) | 17.0 (13.8 to 20.7) | 14.9 (11.0 to 20.0) | 12.3 (9.4 to 15.9) |
| 13 years | 18.2 (14.9 to 22.1) | 17.7 (15.2 to 20.6) | 20.3 (15.1 to 26.8) | 20.7 (18.0 to 23.6) |
| 15 years | 24.6 (18.5 to 31.9) | 20.5 (16.5 to 25.1) | 30.7 (23.1 to 39.7) | 30.1 (25.2 to 35.5) |
| Low FA | 21.3 (15.3 to 29.0) | 19.4 (14.6 to 25.3) | 24.4 (19.2 to 30.6) | 27.6 (22.1 to 33.8) |
| Medium FA | 19.8 (16.0 to 24.4) | 17.9 (15.4 to 20.7) | 20.7 (16.1 to 26.0) | 20.6 (17.3 to 24.3) |
| High FA | 16.3 (11.0 to 23.5) | 18.8 (15.6 to 22.5) | 23.4 (15.3 to 34.1) | 16.6 (12.8 to 21.1) |
| Life satisfaction (0–10), *M* (95% CI) |  |  |  |  |
| Total | 7.43 (7.18 to 7.67) | 7.39 (7.27 to 7.51) | 7.45 (7.33 to 7.56) | 8.05 (7.91 to 8.19) |
| Boys | 7.46 (7.09 to 7.83) | 7.55 (7.41 to 7.70) | 7.62 (7.44 to 7.81) | 8.24 (8.11 to 8.37) |
| Girls | 7.38 (7.15 to 7.62) | 7.20 (7.02 to 7.39) | 7.29 (7.13 to 7.44) | 7.87 (7.69 to 8.04) |
| 11 years | 7.85 (7.53 to 8.16) | 7.81 (7.65 to 7.98) | 7.65 (7.51 to 7.78) | 8.52 (8.37 to 8.68) |
| 13 years | 7.48 (7.23 to 7.74) | 7.25 (7.06 to 7.43) | 7.54 (7.39 to 7.70) | 7.97 (7.82 to 8.11) |
| 15 years | 6.95 (6.61 to 7.29) | 7.04 (6.90 to 7.18) | 7.12 (6.94 to 7.30) | 7.61 (7.37 to 7.85) |
| Low FA | 6.94 (6.64 to 7.24) | 6.96 (6.82 to 7.11) | 7.29 (7.02 to 7.55) | 7.73 (7.48 to 7.98) |
| Medium FA | 7.42 (7.18 to 7.67) | 7.41 (7.23 to 7.58) | 7.51 (7.38 to 7.64) | 8.05 (7.86 to 8.24) |
| High FA | 7.94 (7.73 to 8.14) | 7.75 (7.60 to 7.89) | 7.63 (7.40 to 7.86) | 8.33 (8.19 to 8.48) |

*Note.* Unweighted data; values refer to valid responses for each outcome. 95% CIs account for clustering within schools. *n* = unweighted number of cases per wave and group; FA = family affluence; – = not available.

**Supplementary Table 3**

Interactions of Survey Wave With Sex, Age Group and Family Affluence (Model 1)

| Predictor | Psychological complaints *B* (95% CI) | Low life satisfaction OR (95% CI) | Loneliness OR (95% CI) |
| --- | --- | --- | --- |
| Survey wave × sex (Ref. 2005/06, boys) |  |  |  |
| 2009/10 × Girls | −0.003 (−0.148 to 0.143) | 1.068 (0.658 to 1.732) | 1.300 (0.825 to 2.047) |
| 2013/14 × Girls | 0.033 (−0.129 to 0.195) | 1.092 (0.627 to 1.904) | 1.297 (0.789 to 2.132) |
| 2025/26 × Girls | 0.113 (−0.028 to 0.254) | 1.461 (0.865 to 2.468) | 1.486 (0.961 to 2.299) |
| Survey wave × age group (Ref. 2005/06, 11 years) |  |  |  |
| 2009/10 × 13 years | 0.007 (−0.191 to 0.205) | 1.470 (0.796 to 2.714) | 0.774 (0.444 to 1.351) |
| 2013/14 × 13 years | −0.103 (−0.332 to 0.126) | 0.933 (0.452 to 1.926) | 1.209 (0.637 to 2.292) |
| 2025/26 × 13 years | 0.142 (−0.055 to 0.339) | 1.356 (0.692 to 2.656) | 1.432 (0.820 to 2.499) |
| 2009/10 × 15 years | 0.027 (−0.191 to 0.244) | 1.004 (0.524 to 1.924) | 0.647 (0.362 to 1.158) |
| 2013/14 × 15 years | 0.118 (−0.117 to 0.353) | 0.879 (0.435 to 1.777) | 1.251 (0.669 to 2.341) |
| 2025/26 × 15 years | 0.249 (0.040 to 0.458) | 1.222 (0.624 to 2.396) | 1.417 (0.808 to 2.486) |
| Survey wave × family affluence (Ref. 2005/06, low FA) |  |  |  |
| 2009/10 × Medium FA | 0.086 (−0.107 to 0.280) | 1.480 (0.842 to 2.601) | 0.806 (0.447 to 1.454) |
| 2013/14 × Medium FA | 0.144 (−0.071 to 0.358) | 1.669 (0.871 to 3.200) | 0.820 (0.433 to 1.550) |
| 2025/26 × Medium FA | 0.187 (−0.001 to 0.375) | 1.001 (0.556 to 1.801) | 0.608 (0.346 to 1.067) |
| 2009/10 × High FA | 0.052 (−0.185 to 0.290) | 1.174 (0.511 to 2.700) | 1.040 (0.497 to 2.174) |
| 2013/14 × High FA | 0.229 (−0.038 to 0.495) | 2.316 (0.923 to 5.810) | 1.213 (0.544 to 2.705) |
| 2025/26 × High FA | 0.124 (−0.112 to 0.359) | 0.848 (0.334 to 2.151) | 0.600 (0.289 to 1.248) |

*Note.* Separate models per outcome and interaction: Model 1 (survey wave, age group, sex, family affluence) plus the interaction of survey wave with sex, age group or family affluence; main effects not shown. Overall tests of the interactions (likelihood-ratio tests) are reported in the text. FA = family affluence. Interaction terms for low life satisfaction and loneliness are ratios of odds ratios. Multilevel linear (psychological complaints) and binary logistic regression models (low life satisfaction, loneliness) with random intercepts for schools and for school classes within schools; unweighted data; complete-case analyses. *B* = unstandardized regression coefficient; OR = odds ratio; CI = confidence interval.

**Supplementary Table 4**

Model 2: Complete-Case Analysis Versus Multiple Imputation

| Predictor | Psychological complaints Complete cases *B* (95% CI) | Psychological complaints Multiple imputation *B* (95% CI) | Low life satisfaction Complete cases OR (95% CI) | Low life satisfaction Multiple imputation OR (95% CI) | Loneliness Complete cases OR (95% CI) | Loneliness Multiple imputation OR (95% CI) |
| --- | --- | --- | --- | --- | --- | --- |
| Survey wave |  |  |  |  |  |  |
| 2005/06 (Ref.) |  |  |  |  |  |  |
| 2009/10 | −0.069 (−0.167 to 0.030) | −0.066 (−0.163 to 0.031) | 0.820 (0.600 to 1.120) | 0.793 (0.595 to 1.056) | 0.844 (0.630 to 1.130) | 0.899 (0.677 to 1.193) |
| 2013/14 | 0.044 (−0.067 to 0.155) | 0.018 (−0.089 to 0.125) | 0.768 (0.536 to 1.102) | 0.822 (0.595 to 1.135) | 1.124 (0.808 to 1.562) | 1.168 (0.855 to 1.596) |
| 2025/26 | 0.169 (0.071 to 0.266) | 0.163 (0.068 to 0.258) | 0.283 (0.201 to 0.397) | 0.292 (0.215 to 0.398) | 0.790 (0.591 to 1.056) | 0.816 (0.616 to 1.080) |
| Age |  |  |  |  |  |  |
| 11 years (Ref.) |  |  |  |  |  |  |
| 13 years | 0.125 (0.064 to 0.186) | 0.126 (0.070 to 0.183) | 1.068 (0.844 to 1.352) | 1.113 (0.896 to 1.383) | 1.144 (0.934 to 1.402) | 1.218 (1.010 to 1.467) |
| 15 years | 0.196 (0.130 to 0.262) | 0.210 (0.148 to 0.272) | 1.196 (0.934 to 1.530) | 1.232 (0.980 to 1.548) | 1.533 (1.244 to 1.890) | 1.625 (1.341 to 1.969) |
| Sex |  |  |  |  |  |  |
| Boys (Ref.) |  |  |  |  |  |  |
| Girls | 0.298 (0.252 to 0.343) | 0.290 (0.247 to 0.333) | 1.670 (1.382 to 2.019) | 1.572 (1.319 to 1.872) | 2.275 (1.940 to 2.667) | 2.140 (1.843 to 2.485) |
| Family affluence |  |  |  |  |  |  |
| Low (Ref.) |  |  |  |  |  |  |
| Medium | 0.008 (−0.053 to 0.069) | 0.005 (−0.056 to 0.066) | 0.616 (0.497 to 0.765) | 0.622 (0.506 to 0.765) | 0.910 (0.746 to 1.112) | 0.944 (0.778 to 1.146) |
| High | 0.013 (−0.063 to 0.088) | 0.010 (−0.064 to 0.084) | 0.367 (0.267 to 0.505) | 0.397 (0.292 to 0.541) | 0.984 (0.764 to 1.266) | 1.000 (0.784 to 1.275) |
| Schoolwork pressure |  |  |  |  |  |  |
| Low (Ref.) |  |  |  |  |  |  |
| High | 0.257 (0.204 to 0.309) | 0.247 (0.196 to 0.297) | 1.467 (1.200 to 1.794) | 1.569 (1.301 to 1.892) | 1.379 (1.166 to 1.633) | 1.343 (1.146 to 1.575) |
| Communication with parents |  |  |  |  |  |  |
| Difficult/very difficult (Ref.) |  |  |  |  |  |  |
| Very easy/easy | −0.566 (−0.636 to −0.495) | −0.548 (−0.618 to −0.478) | 0.357 (0.285 to 0.447) | 0.368 (0.295 to 0.460) | 0.318 (0.261 to 0.387) | 0.326 (0.270 to 0.393) |
| Classmate support | −0.253 (−0.287 to −0.220) | −0.255 (−0.288 to −0.223) | 0.512 (0.453 to 0.578) | 0.513 (0.456 to 0.577) | 0.548 (0.491 to 0.611) | 0.560 (0.505 to 0.620) |
| *n* | 4,734 | 5,473 | 4,734 | 5,473 | 4,729 | 5,473 |

*Note.* Multiple imputation of missing values in outcomes and predictors among adolescents with a valid age group, with 20 imputed data sets (multilevel predictive mean matching with school classes as clusters); estimates pooled using Rubin's rules. Models as in Table 4, with random intercepts for schools and for school classes within schools; unweighted data. *B* = unstandardized regression coefficient; OR = odds ratio; CI = confidence interval.

**Supplementary Figure 1**

Flow chart of participants included in the analyses (STROBE)

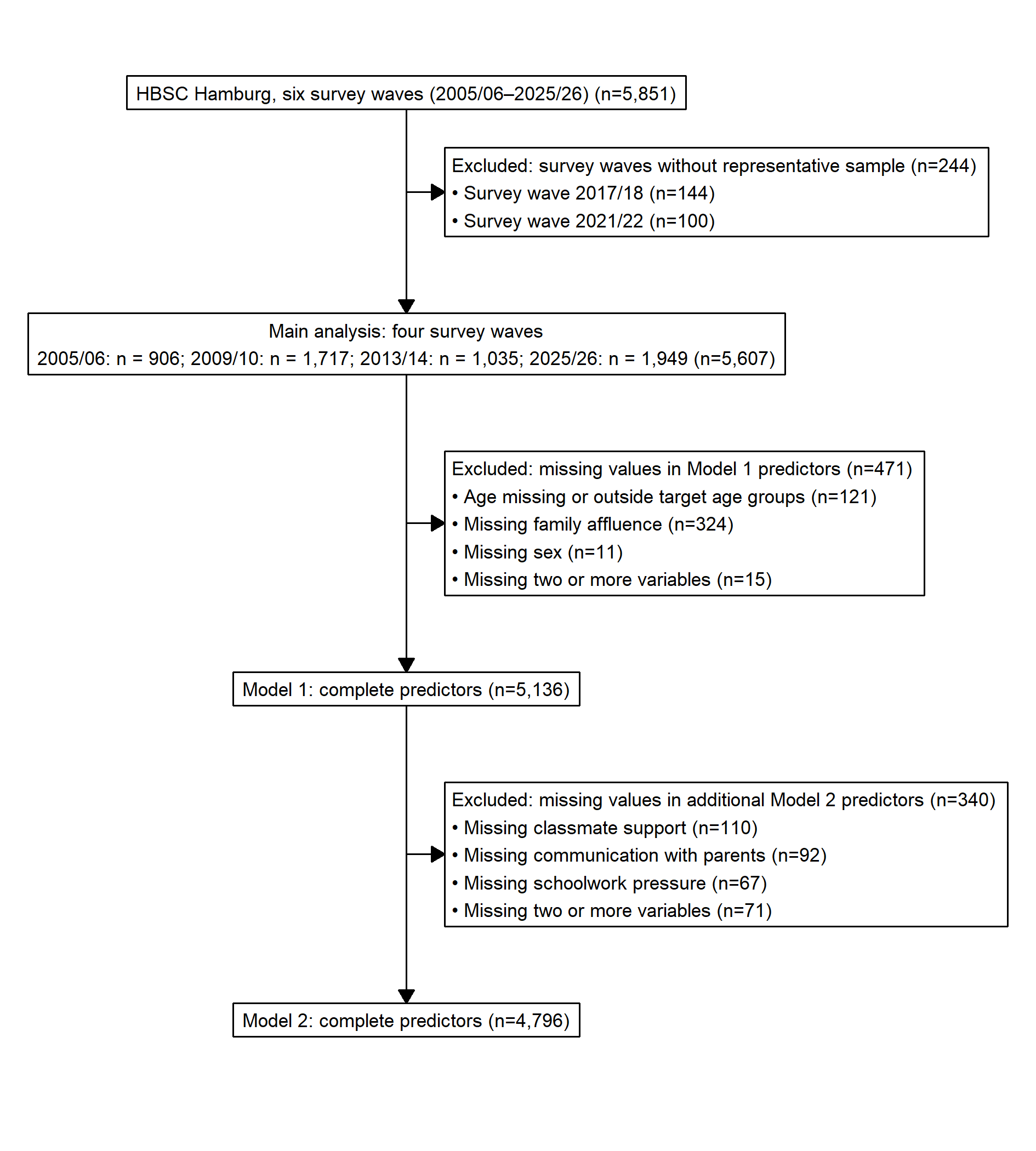

*Note.* Excluded participants are counted under the first reason that applies; ‘missing two or more variables’ combines participants with several missing values. Missing values in the outcomes further reduce the analytic sample per model: Model 1: psychological complaints n = 5,056, low life satisfaction n = 5,050, loneliness n = 5,048; Model 2: psychological complaints n = 4,734, low life satisfaction n = 4,734, loneliness n = 4,729. Sensitivity analysis with multiple imputation (Model 2; adolescents with a valid age group): n = 5,473.
